# Interplay Between Late-Midlife Cardiovascular Risk and amyloid-β positivity on Cognitive Decline in Cognitively Unimpaired Individuals at Increased Risk for Alzheimer’s Disease

**DOI:** 10.64898/2026.12.29.26371715

**Authors:** Lídia Mulet Pons, Gonzalo Sánchez-Benavides, David López-Martos, Ana Fernández-Arcos, Jordi Huguet, Ana Harris Martínez, Kaj Blennow, Henrik Zetterberg, Marc Suárez-Calvet, David Vállez-García, Juan Domingo Gispert, Oriol Grau-Rivera, Gemma Salvadó

**Affiliations:** Barcelonaβeta Brain Research Center (BBRC), Pasqual Maragall Foundation, Barcelona, Spain; Hospital del Mar Research Institute, Barcelona, Spain; Centro de Investigación Biomédica en Red de Fragilidad y Envejecimiento Saludable (CIBER-FES), Instituto de Salud Carlos III, Madrid, Spain; Department of Psychiatry and Neurochemistry, Institute of Neuroscience and Physiology, The Sahlgrenska Academy, University of Gothenburg, Gothenburg, Sweden; Clinical Neurochemistry Laboratory, Sahlgrenska University Hospital, Mölndal, Sweden; Paris Brain Institute, ICM, Pitié-Salpêtrière Hospital, Sorbonne University, Paris, France; Neurodegenerative Disorder Research Center, Division of Life Sciences and Medicine, Department of Neurology, Institute on Aging and Brain Disorders, University of Science and Technology of China and First Affiliated Hospital of USTC, Hefei, P. R. China; Department of Neurodegenerative Disease, UCL Institute of Neurology, London, UK; UK Dementia Research Institute at UCL, London, UK; Department of Pathology and Laboratory Medicine, University of Wisconsin School of Medicine and Public Health, Madison, WI, USA; Wisconsin Alzheimer’s Disease Research Center, University of Wisconsin School of Medicine and Public Health, Madison, WI, USA; Hospital del Mar, Neurology, Barcelona, Spain; Centro de Investigación Biomédica en Red Bioingeniería, Biomateriales y Nanomedicina (CIBER-BBN), Madrid, Spain; Clinical Memory Research Unit, Department of Clinical Sciences Malmö, Lund University, Lund, Sweden

**Keywords:** Keywords: Cardiovascular risk factors, Hypertension, Cognitive decline, Alzheimer’s Disease, preclinical Alzheimer’s Disease, Amyloid pathology, Cerebral small vessel disease, White matter hyperintensities, Perivascular spaces

## Abstract

**Introduction:** We investigated associations between late-midlife cardiovascular risk factors (CVRFs), early Alzheimer’s disease (AD) pathology, and longitudinal cognitive decline, as well as the potential roles of white matter hyperintensities (WMH) and perivascular spaces (PVS) in cognitively unimpaired individuals at increased risk of AD dementia.

**Methods:** We included 288 cognitively unimpaired individuals (mean age: 60.8 ± 4.6 years) from ALFA+ study, assessed at baseline and mean follow-up intervals of 3.3 and 6.6 years. Baseline vascular predictors included the Framingham Risk Score (FRS) and six CVRFs. Aβ positivity was determined using CSF Aβ42/40 or Aβ-PET. Global and regional WMH and PVS volumes were automatically quantified from MRI. Linear mixed-effects models examined associations of CVRFs with cognitive decline according to Aβ positivity. Exploratory causal mediation and moderated mediation analyses assessed the mediating roles of WMH and PVS.

**Results:** Hypertension was associated with steeper cognitive decline beyond FRS. This association was moderated by Aβ status and was significantly stronger in Aβ+ individuals (β_int = −0.064 per year, p = 0.008). In exploratory analyses, WMH volume was associated with hypertension (β = 0.419, p < 0.001) and cognitive decline (β = −0.041 per year, p = 0.025) but did not mediate this association, even when accounting for Aβ positivity moderation. PVS volume was unrelated to hypertension or cognitive decline.

**Discussion:** Late-midlife hypertension and Aβ positivity interact to accelerate cognitive decline in preclinical AD. This interplay was not mediated by WMH or PVS burden, suggesting that other pathways of cerebrovascular injury or dysfunction may be involved.

## 1 Background

Alzheimer’s disease (AD) is the most prevalent cause of dementia worldwide, accounting for approximately 60–70% of cases [1]. Amyloid-beta (Aβ) pathology plays an initiating role in AD, triggering a prolonged preclinical stage [2], followed by the accumulation of tau tangles, contributing to neurodegeneration and subsequent cognitive and functional decline [3]. Beyond these hallmarks, AD is increasingly recognized as a multifactorial where mixed AD and vascular pathology, which contributes to cognitive impairment [4,5], is more common in late-onset dementia than isolated AD pathology [6]. Cerebral small vessel disease (cSVD) [7] is particularly prevalent, being reported in approximately 75% of autopsy-confirmed cases [8]. Another key vascular feature is cerebral amyloid angiopathy, characterized by Aβ deposition in cerebral vessel walls, contributing to cerebrovascular dysfunction by compromising vessel integrity and impairing perivascular Aβ clearance [9]. Thus, vascular factors may contribute to dementia independently or by interacting with AD-related pathology, potentially influencing progression of cognitive decline [10].

The preclinical stage of AD provides an important opportunity to investigate modifiable factors that may influence cognitive trajectories before clinical impairment [2]. Cardiovascular risk factors (CVRFs) have been independently associated with an increased risk of dementia and cognitive decline [11,12], with cumulative exposure potentially contributing to these outcomes [13,14]. Their contribution is particularly relevant in midlife [15], and multidomain interventions targeting cardiovascular health may help mitigate dementia risk [16,17]. Among CVRFs, hypertension and elevated low-density lipoprotein (LDL) cholesterol are established AD risk factors associated with higher AD biomarker levels [18,19].

Although the independent effects of cardiovascular risk and Aβ pathology on cognitive decline have been extensively reported [20,21], fewer studies have examined whether Aβ pathology modifies the association between cardiovascular risk and cognitive decline in cognitively unimpaired individuals [22,23]. In these asymptomatic individuals, interactions with Aβ have been reported for the Framingham Risk Score (FRS) [22] and marginally for hypertension and obesity in old adults [23]. However, findings have been mixed, as other studies, conducted in more heterogeneous samples in terms of cognitive status and AD biological stage, including population-based cohorts, reported no significant independent or interactive effects of cardiovascular risk and Aβ pathology on cognitive decline [24–26]. This variability may partly reflect differences in sample characteristics, CVRFs assessed, and methods. Altogether, the interplay between cardiovascular risk and Aβ pathology remains poorly understood in the preclinical stage of AD. The few studies in cognitively unimpaired individuals have mostly relied on composite scores or few risk factors and a single cognitive outcome. Longitudinal studies of middle-aged, cognitively unimpaired individuals at increased risk of AD dementia, in whom preclinical AD pathology is more prevalent, may provide greater sensitivity to detect these associations than population-based studies [26].

Systemic CVRFs have been associated with several neuroimaging hallmarks of cSVD, such as white matter hyperintensities (WMH), which reflect chronic ischemic injury to the white matter, and enlarged perivascular spaces (PVS), which may reflect distinct processes such as vascular dysfunction and impaired perivascular clearance [27,28]. Whether cSVD mediates the association between CVRFs and cognitive decline or CVRFs exert independent effects remains unclear, particularly given the additive and interactive contributions of cSVD and AD pathology to cognitive impairment [29,30]. The heterogeneous distribution and aetiology of cSVD markers suggest that they may reflect multiple vascular and AD-related processes [31–34], underscoring the need to disentangle the respective contributions of these pathologies to cognitive decline during preclinical AD.

To address these gaps, the present study investigated the association between late-midlife CVRFs and Aβ status and longitudinal cognitive decline over a mean follow-up of 6.6 years in a cognitively unimpaired cohort enriched for AD dementia risk. Specifically, we aimed to: (1) assess the association between baseline CVRFs and longitudinal cognitive decline and identify the vascular mechanism most strongly associated with them; (2) determine whether this association with cognitive decline was independent of Aβ status or whether Aβ status modified this association; and, as exploratory analyses, (3) investigate whether cerebrovascular pathways, assessed by global and regional WMH and PVS, mediate these relationships.

## 2 Methods

### 2.1 Participants

Participants were selected from the longitudinal ALFA+ study, which comprises cognitively unimpaired individuals nested within the ALFA (ALzheimer and Families) parent cohort [35]. The ALFA parent cohort was established as a research platform to investigate the early pathophysiological changes associated with preclinical AD. It includes 2,743 individuals aged 45–74 years at recruitment, enriched for familial and genetic risk of AD dementia, as most participants are offspring of patients with a diagnosis of AD and the sample is characterized by a high prevalence of the apolipoprotein E (*APOE*) ε4 allele [36].

The present study included all participants with complete demographic and *APOE* genotype data, cognitive assessments at baseline and both follow-up visits (3.25 ± 0.45 and 6.57 ± 0.60 years after baseline), baseline characterization of cardiovascular risk factors and Aβ positivity as measured by cerebrospinal fluid (CSF) or by positron emission tomography (PET), and magnetic resonance imaging (MRI) data that had previously passed quality control. At baseline, all participants were free of dementia, with a Mini-Mental State Examination (MMSE) score ≥ 27 and a Clinical Dementia Rating (CDR) score of 0.

The ALFA+ study was approved by the Independent Ethics Committee of “Parc de Salut Mar,” Barcelona, it is registered at Clinicaltrials.gov (Identifier: NCT02485730), and all participants gave written informed consent.

### 2.2 Cognitive data

The primary cognitive outcome in this study was a modified version of the Preclinical Alzheimer’s Cognitive Composite (PACC), a validated cognitive composite measure sensitive to early cognitive changes in preclinical AD, which comprises measures of immediate and delayed episodic memory, semantic fluency, and processing speed [37]. This modified PACC excludes the MMSE, given its ceiling effects in cognitively unimpaired individuals and the reduced sensitivity to Aβ-related decline associated with its inclusion. Episodic memory was assessed using total immediate recall on the Free and Cued Selective Reminding Test and total delayed recall on the Logical Memory subtest of the Wechsler Memory Scale–Fourth Edition (WMS-IV). Semantic fluency was assessed by the number of animals named in 1 minute, and processing speed was assessed using the Coding subtest of the Wechsler Adult Intelligence Scale (WAIS). Higher scores on all individual cognitive tests indicated better cognitive performance. Individual cognitive scores were standardized as z-scores using the baseline mean and standard deviation of a robust CSF biomarker–negative reference group (A-T-[N]-, n = 248), as previously described in the ALFA+ cohort [38]. Cognitive performance was assessed at baseline and at two follow-up visits, occurring 3.25 ± 0.45 and 6.57 ± 0.60 years after baseline, respectively.

Secondary analyses examined composite scores across five specific cognitive domains: attention, episodic memory, visuospatial ability, language, and executive function. Further methodological details are provided in the Supplementary Methods.

### 2.4 Baseline vascular risk factors

The FRS was used as a marker of 10-year risk for developing a cardiovascular disease created by The Framingham Study. This score is based on sex-specific models that include age, total and high-density lipoprotein cholesterol, systolic blood pressure, treatment for hypertension, smoking, and diabetes status [39]. FRS could not be computed in 27 participants (9.6%) because of missing total cholesterol, HDL cholesterol, diabetes status and/or systolic blood pressure, due to incomplete clinical records. Rather than excluding these participants, missing FRS components were handled with multiple imputations. Missingness was also explored descriptively (see Statistical Analysis and Results).

In addition, participants were classified according to the presence or absence of six CVRFs: hypertension, obesity, diabetes, dyslipidemia, smoking, and physical inactivity. Cardiovascular risk factors were classified according to established clinical guidelines and cut-off values to capture potential cardiovascular risk and vascular burden, beyond the presence of established clinical diagnoses. Diabetes was defined by self-reported diagnosis, use of antidiabetic medication (oral hypoglycemic agents or insulin), or glycated hemoglobin (HbA1c) ≥ 6.5% according to American Diabetes Association [40]. Among the whole ALFA+ participants, baseline data on metabolic conditions was missing for some participants due to incomplete clinical records (n = 60). Therefore, a conservative approach was adopted to impute missing baseline diabetes status considering its chronicity based on longitudinal glycaemic stability. Participants with HbA1c levels below 5.7% (the threshold for prediabetes, [40]) at baseline and both follow-up visits, and no diabetes diagnosis at either follow-up visit were classified as non-diabetic at baseline when their baseline diabetes status was missing. Dyslipidemia was defined by self-reported diagnosis, use of lipid-lowering medication, total cholesterol ≥ 240 mg/dL, or low-density lipoprotein cholesterol ≥ 130 mg/Dl following the 2025 European Society of Cardiology (ESC) and the European Atherosclerosis Society (EAS) Guidelines [41]. Hypertension was defined by self-reported diagnosis, use of antihypertensive medication, systolic blood pressure ≥ 140 mmHg, or diastolic blood pressure ≥ 90 mmHg, in accordance with the 2024 ESC Guidelines [42]. Obesity was defined as a body mass index ≥ 30 kg/m² complemented with an adiposity measure based on waist circumference > 102 cm in men and > 88 cm in women, as recommended by The Lancet Diabetes & Endocrinology Commission [43]. Smoking status was assessed based on current smoking. Physical inactivity was defined as engaging in less than 150 minutes of moderate-intensity physical activity per week or less than 75 minutes of vigorous-intensity physical activity per week, in accordance with the 2019 American College of Cardiology/American Heart Association (ACC/AHA) guidelines [44]. Each CVRFs was classified as present (yes) or absent (no) according to whether participants met the predefined criteria for each risk factor.

### 2.5 CSF biomarkers

CSF samples were collected by lumbar puncture and stored at −80 °C within 2 h of collection, following a standardized protocol described elsewhere [45]. CSF Aβ42, Aβ40 and neurofilament light chain (NfL) biomarkers were measured with robust prototype assays as part of the NeuroToolKit, a panel of exploratory robust prototype immunoassays, on cobas® e411 and cobas e601 modules (Roche Diagnostics International Ltd, Rotkreuz, Switzerland). In contrast, CSF p-tau181 was measured using the electrochemiluminescence Elecsys® Phospho-Tau (181 P) CSF immunoassay on a fully automated cobas e601 module (Roche Diagnostics International Ltd, Rotkreuz, Switzerland). All measurements were performed at the Clinical Neurochemistry Laboratory, Sahlgrenska University Hospital, Mölndal, Sweden, by board-certified laboratory technicians who were blinded to diagnostic and other clinical data.

In the present study, CSF Aβ42/40, p-tau181, and NfL were used as biomarkers of amyloid (A), tau (T), and neurodegeneration (N), respectively [4]. Given evidence that reductions in CSF Aβ42 may detect Aβ-related changes earlier than Aβ-PET in the earliest stages of AD [46], CSF biomarkers were prioritized for Aβ positivity classification. Participants were classified as Aβ-positive (Aβ+) based on a CSF Aβ42/40 ratio below 0.071, using a previously validated cutoff in the ALFA+ cohort [47].

### 2.6 Imaging acquisition and processing

ALFA+ participants underwent MRI using a 3T Philips Ingenia CX scanner and Aβ-PET imaging using a Siemens Biograph mCT PET/CT scanner. A cranial computed tomography scan was acquired before PET imaging for attenuation correction.

#### 2.6.1 MRI acquisition and processing

The MRI protocol included a 3D T1-weighted (T1w) turbo field echo (TFE) sequence and a 3D T2-weighted fluid-attenuated inversion recovery (FLAIR) turbo spin echo (TSE) sequence. MRI acquisition parameters and the assessment of image quality and incidental findings by a trained neuroradiologist have been previously described in the ALFA cohort [48].

#### 2.6.2 Aβ-PET acquisition and processing

Aβ-PET images were acquired 90–110 min after the administration of 185 MBq [^18^F]flutemetamol. Detailed acquisition and image reconstruction procedures have been previously described by Salvadó et al. [49]. For motion correction, the PET frames were realigned to the first frame and subsequently averaged to generate a static PET image. The resulting static PET images were co-registered to the corresponding T1w MRI images. Both T1w images and co-registered PET images were then spatially normalized to Montreal Neurological Institute (MNI) space using SPM12. The standardized uptake value ratio (SUVR) was calculated in MNI space using the standard Centiloid (CL) cortical target region (https://www.gaain.org/centiloid-project) with the whole cerebellum as the reference region. We then converted the SUVR values into the CL scale using a previously calibrated conversion equation. In the CL scale, CL=0 corresponds with absence of Aβ in young controls, and CL=100 corresponds with the burden of a typical mild-to-moderate AD dementia patient [49].

For participants without available CSF biomarkers (n = 14), Aβ positivity was determined using Aβ-PET, with a threshold of 20 CL [50].

### 2.7 cSVD markers segmentation and quantification

Probabilistic WMH maps were obtained from co-registered T1w and T2-weighted FLAIR images using Bayesian Model Selection (BaMoS), a fully automated, unsupervised algorithm based on a hierarchical Gaussian mixture model that identifies white matter lesions by modelling abnormal image intensities while accounting for normal brain tissue variability [51]. PVS segmentation masks were obtained from T1w images using Perivascular space Identification Nnunet for Generalised Usage (PINGU), a fully automated, deep learning-based pipeline that uses a 3D convolutional neural network (U-Net) architecture for voxel-wise PVS segmentation. The pipeline includes image intensity normalization and spatial resampling before segmentation [52].

WMH volumes were estimated by summing voxel-wise WMH probabilities, whereas PVS volumes were derived from the binary segmentation masks. Global WMH and PVS volumes were defined as the total WMH and PVS volumes across both cerebral hemispheres.

On the one hand, regional WMH volumes were calculated within the four major supratentorial arterial territories defined by the Digital 3D Brain MRI Arterial Territories Atlas [53]: the anterior cerebral artery (ACA), middle cerebral artery (MCA), posterior cerebral artery (PCA), and vertebrobasilar (VB) territories (Fig. 1A). On the other hand, WMH distribution according to lesion depth was assessed using a four-layer model based on the relative distance between the lateral ventricles and the cortical grey matter, as in previously described [54]. Hence, periventricular WMH volume was calculated by summing WMH volumes in layers 1 and 2, whereas juxtacortical WMH volume was calculated by summing volumes in layers 3 and 4 (Fig. 1B).

**Figure 1.**
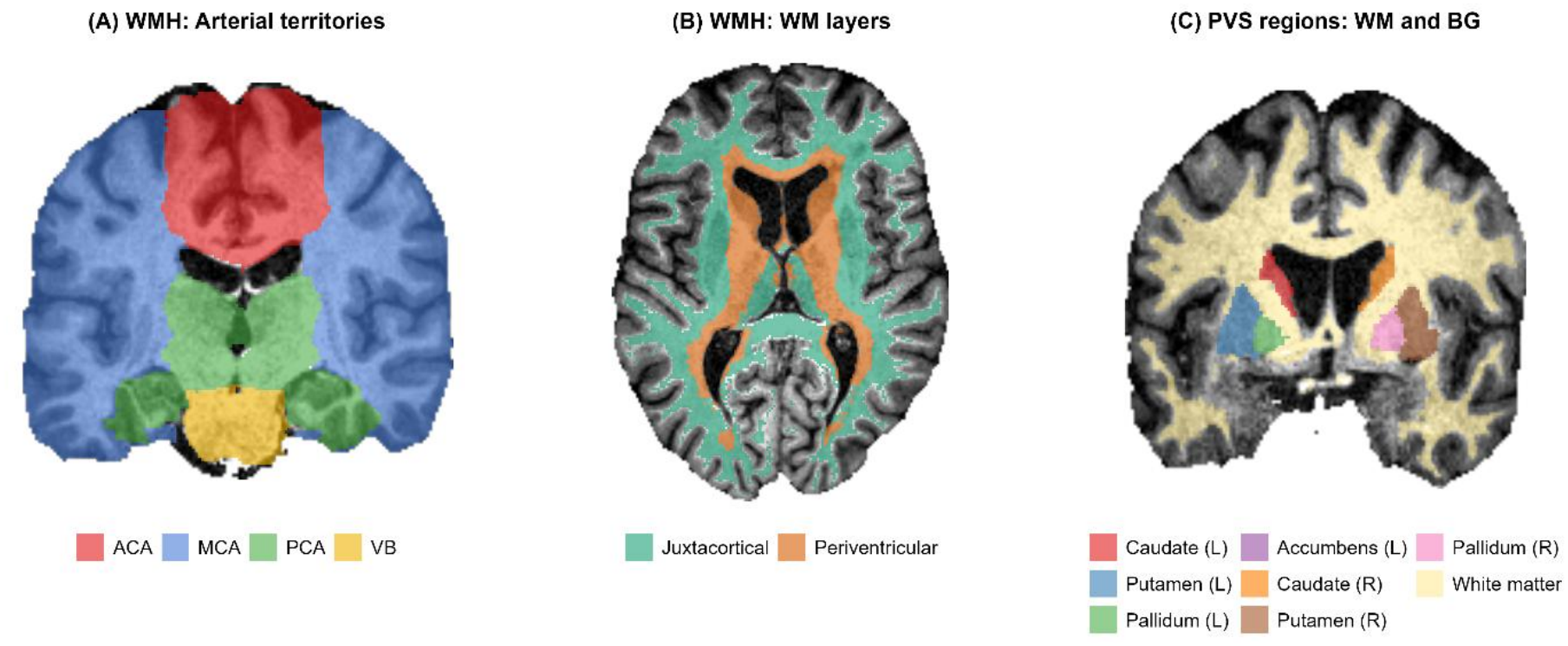
Representation of areas for WMH and PVS. Randomly selected subject from the study sample. The T1-weighted image and the maps were affinely registered to MNI152 standard space (version X) and the maps are overlaid on the registered T1-weighted image. (A) Arterial territory maps (coronal slice, y = 115 mm): ACA, MCA, PCA and VB. (B) WM layer maps (axial slice, z = 87 mm): juxtacortical and periventricular regions. Maps A and B were used to derive regional WMH volumes. (C) ROIs used to assess PVS in WM and BG (coronal slice, y = 134 mm), from which regional PVS volumes were derived. Images are shown in neurological convention. For this illustration, we randomly selected a subject from the study sample. Abbreviations: WMH, white matter hyperintensity; PVS, perivascular spaces; ROIs, regions of interest; WM, white matter; BG, basal ganglia; ACA, anterior cerebral artery; MCA, middle cerebral artery; PCA, posterior cerebral artery; VB, vertebrobasilar; L, left; R, right.

Regional PVS volumes were quantified within white matter and basal ganglia regions of interest (ROI) derived from FreeSurfer v7.1.1 anatomical segmentations [55] (Fig. 1C). The basal ganglia ROI consisted of the thalamus, caudate, putamen, pallidum, nucleus accumbens, and ventral diencephalon.

Total intracranial volume (TIV), the volumes of the arterial territories, depth white matter layers, basal ganglia, and WM were calculated for normalization purposes. WMH volumes were normalized by calculating the ratio of each lesion volume to the volume of the corresponding reference region. These procedures yielded one global WMH and one global PVS volume, four arterial territory-specific WMH volumes, two depth-specific WMH volumes, and two region-specific PVS volumes.

In the present study, WMH (primary) and PVS (secondary) were used as neuroimaging markers of cSVD and biomarkers of vascular (V) contributors of non-AD copathology [4].

### 2.8 Statistical analysis

Statistical analysis was conducted using R 4.6.0. Variables with right-skewed distributions were log-transformed before statistical analysis such as NfL, pTau181, WMH, and PVS volumes. Differences in continuous variables between Aβ+ and Aβ- participants at baseline were assessed using the T-test, whereas categorical variables were analyzed using the chi-square test (X²).

To address the first research question and elucidate the main association between CVRFs and cognitive decline, a linear mixed-effects (LME) model was conducted to examine longitudinal changes in PACC, with the interaction between baseline FRS and time (FRS × time) as the main predictor. Missing FRS components (total cholesterol, HDL cholesterol, systolic blood pressure, and diabetes status) were imputed using chained equations (*mice* R package, version 3.19.0; 30 imputations, 5 iterations), with predictive mean matching for continuous variables and logistic regression for diabetes. The imputation model included all analysis-model variables. FRS scores were calculated within each imputed dataset, and LME model estimates were pooled using Rubin’s rules (*mitml* R package, version 0.4.5). Associations between FRS missingness and demographic and clinical variables were assessed using logistic regression. Robustness was evaluated through a complete-case sensitivity analysis restricted to participants with observed baseline FRS values.

To further investigate the vascular mechanisms behind the main association, six independent LME models, one for each CVRFs, were implemented, focusing on the interaction between each CVRF and time (CVRF × time) as the main predictor. False Discovery Rate (FDR) correction was applied to p-values using the Benjamini–Hochberg procedure. We conducted sensitivity analyses by (1) including both the FRS and putative CVRFs mechanisms in the same model to compare their predictive value for cognitive decline, and (2) adjusting the model for additional CVRFs considered potential confounders.

After identifying a putative vascular mechanism, we addressed the second research question by testing whether its association with cognitive decline was independent of Aβ status and if Aβ status modified this association, suggesting a potential synergistic effect. First, we adjusted the independent LME models for Aβ positivity to assess independent effects. Second, we tested the three-way interaction between time, CVRFs, and Aβ positivity (time × CVRFs × Aβ positivity) to examine whether Aβ positivity moderated the association between CVRFs and cognitive decline. This allowed us to assess whether the association between CVRFs and cognitive decline varied according to the presence of underlying AD pathology. To further characterize significant interactions, we estimated the rate of cognitive change over time separately for each combination of CVRF status (Yes/No) and Aβ status (positive/negative). This allowed us to assess the direction and magnitude of cognitive change within each combination. These model-based slopes were obtained with the *emtrends* function of the *emmeans* R package (version 2.0.3.), with degrees of freedom calculated using the Kenward–Roger approximation. We conducted sensitivity analyses including additional models adjusted for concomitant AD-related pathology, specifically p-tau181 and NfL.

Secondary analyses examined associations between baseline CVRFs and longitudinal changes in domain-specific scores (attention, memory, visuospatial ability, language, and executive function). Methods and results are reported in the Supplementary Methods and Supplementary Results sections of the Supplementary Material, respectively.

All LME models were fitted with random intercepts and slopes for each participant, and adjusted for age, sex, years of education, and *APOE ε4* status. Time was modelled as a continuous variable, expressed in years since baseline. Accordingly, the time coefficient represents the estimated annual change in the outcome. The normality of the residuals from each model was assessed by Quantile-Quantile (Q-Q) plots.

Finally, causal mediation analyses were conducted using the *mediation* R package (version 4.5.1) to examine whether baseline cSVD markers individually (M) mediated the association between hypertension (X) and PACC slope (Y). WMH was considered the primary cSVD marker of interest, whereas PVS was examined as a secondary marker. Individual cognitive trajectories were estimated using an LME model with standardized PACC as the outcome, standardized time as a fixed effect, and participant-specific random intercepts and slopes. Individual PACC slopes were derived by summing the fixed time-effect coefficient and each participant’s random-slope (BLUP), with lower values indicating steeper cognitive decline.

Separate mediator models (cSVD marker ∼ hypertension + covariates) and outcome models (PACC slope ∼ hypertension + cSVD marker + covariates) were fitted for each marker, adjusting for age, sex, years of education, and *APOE ε4* status, with all variables previously z-standardized. cSVD markers included global and regional WMH and PVS volumes. For regional analyses, p-values were adjusted for multiple comparisons across regions of interest using the FDR procedure.

We estimated the average causal mediation effect (ACME), the average direct effect (ADE), the total effect, and the proportion mediated. Confidence intervals were obtained with nonparametric bootstrapping (5,000 resamples, bias-corrected and accelerated), and effects were considered significant when the 95% CI excluded zero. Model assumptions were checked through residual plots in both mediator and outcome models.

To examine whether the mediation pathways differed by Aβ positivity, it was included as a moderator in both the mediator (cSVD marker ∼ hypertension × Aβ positivity + covariates) and outcome (PACC slope ∼ hypertension × Aβ positivity + cSVD marker × Aβ positivity + covariates) models previously defined. Covariates were unchanged. ACME and ADE of hypertension were then estimated separately in Aβ- and Aβ+ participants, with the same bootstrapping procedure (5,000 resamples, bias-corrected and accelerated). Between-group differences in ACME and ADE (Δ = Aβ- minus Aβ+) were tested with the *test.modmed* function (5,000 simulations).

Statistical significance was set at a two-sided p < 0.05 for all analyses (FDR-adjusted for multiple comparisons, where applicable).

## 3 Results

### 3.1 Sample descriptives

Baseline information of participants is summarized in Table 1. The 288 baseline participants included late middle-aged participants (mean age of 60.75 ± 4.58 years) from ALFA+ cohort with cardiovascular, fluid biomarkers and neuroimaging data available at baseline and cognitive data further available in 3.25 and 6.57 years of follow-up: 59% were female, highly educated (13.6 ± 3.54), 54% *APOE ε4* carriers and 33% Aβ+. Overall, the sample presented an intermediate cardiovascular burden at baseline given the FRS mean was 12% ± 7% (low risk: <10%; intermediate: 10-20%; high: >20%) [39]. Dyslipidemia was the most prevalent CVRFs (79%), followed by hypertension and obesity, which showed similar prevalence rates (∼42%). Physical inactivity, smoking, and diabetes were the least prevalent CVRFs (Fig. 2A). Participants presented a median of 2 CVRFs at baseline (25th–75th percentile: 2–3).

**Figure 2.**
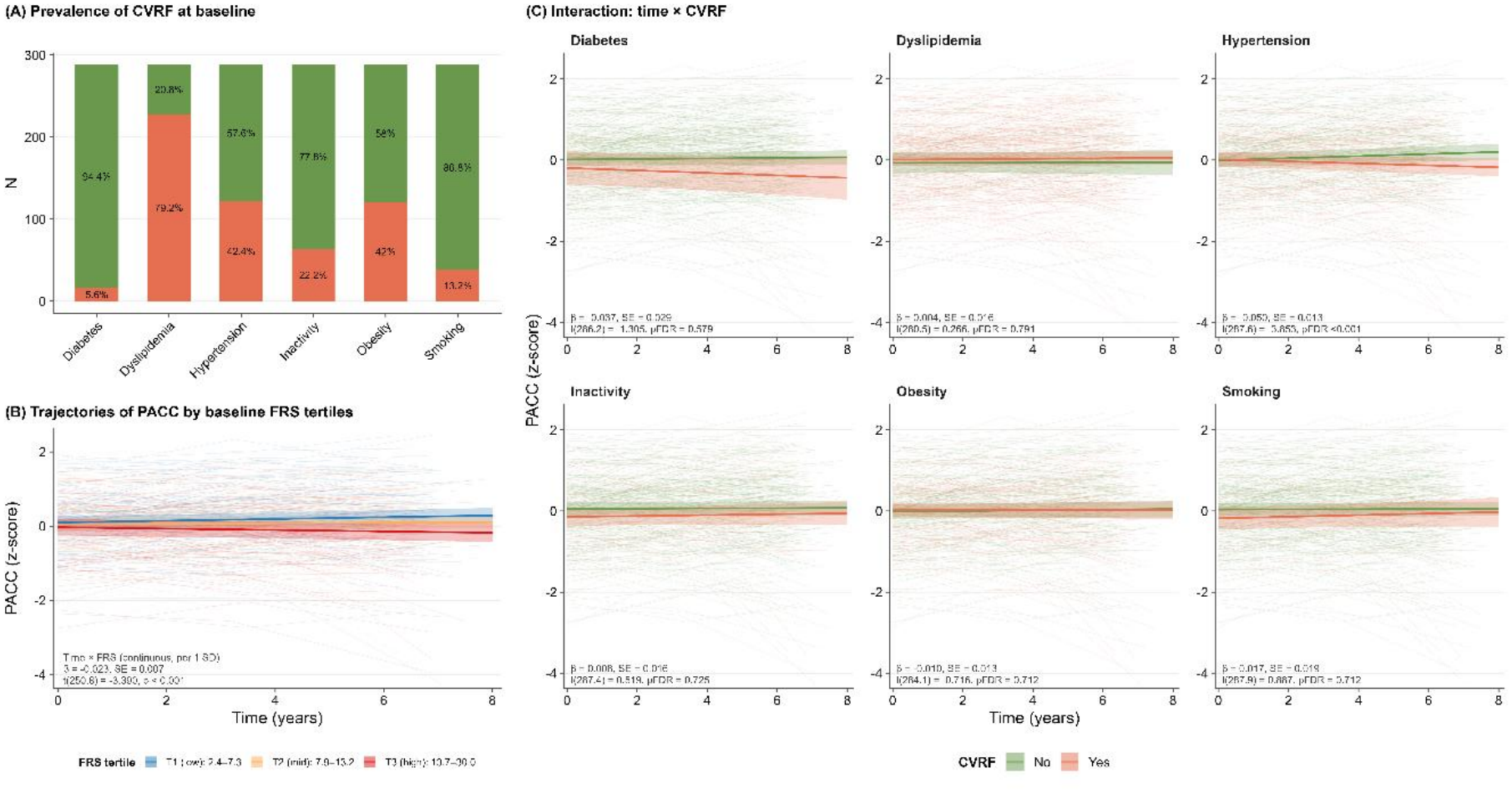
Baseline prevalence of CVRFs and longitudinal PACC trajectories by baseline CVRF status. (A) Prevalence of each CVRF at baseline. Bars show the number of participants (N) with (red) and without (green) each CVRF; percentages are shown within bars. (B) Longitudinal PACC (z-score) trajectories by baseline FRS tertiles. Thin lines show individual trajectories and thick lines and bands show model-predicted means with 95% CI. Higher FRS, studied as a continuous variable but displayed here by tertiles (highest tertile in red), was associated with greater PACC decline over time. (C) Longitudinal PACC (z-score) trajectories by each individual baseline CVRFs status. LME models were adjusted for baseline age, sex, years of education, and *APOE ε4* status. Individual CVRFs models with FDR-adjusted p-values: only baseline hypertension significantly predicted PACC decline (time × hypertension), with participants with hypertension (red) showing steeper PACC decline than those non-hypertensives (green). Shaded areas represent 95% CI. Thin lines show individual participant trajectories. Abbreviations: CVRFs, cardiovascular risk factor; PACC, preclinical alzheimer’s cognitive composite; FRS, Framingham risk score; SE, standard error; FDR, False Discovery Rate; CI, confidence interval.

**Table 1.** Baseline characteristics at baseline of the overall sample and according to Aβ positivity.

| **Variables** | **N** | **All**<br>**(n = 288)** | **Aβ+**<br>**(n = 95)** | **Aβ-**<br>**(n = 193)** | **p-value** |
|---|---|---|---|---|---|
| Age (years) | 288 | 60.75 ± 4.58 | 61.81 ± 4.76 | 60.23 ± 4.41 | 0.007 |
| Education (years) | 288 | 13.6 ± 3.54 | 13.32 ± 3.73 | 13.74 ± 3.44 | 0.358 |
| Female sex, n (%) | 288 | 171 (59.37) | 57 (60.0) | 114 (59.1) | 0.980 |
| *APOE ε4* status, n (%) | 288 | 155 (53.81) | 69 (72.6) | 86 (44.6) | <0.001 |
| FRS (%) | 261 | 11.75 ± 7.42 | 11.75 ± 7.68 | 11.75 ± 7.31 | 0.996 |
| Hypertension, n (%) | 288 | 122 (42.36) | 40 (42.1) | 82 (42.5) | 1.000 |
| Diabetes, n (%) | 288 | 16 (5.55) | 6 (6.3) | 10 (5.2) | 0.903 |
| Dyslipidemia, n (%) | 288 | 228 (79.16) | 79 (83.2) | 149 (77.2) | 0.309 |
| Smoking, n (%) | 288 | 38 (13.2) | 11 (11.6) | 27 (14.0) | 0.701 |
| Obesity, n (%) | 288 | 121 (42.01) | 41 (43.2) | 80 (41.5) | 0.881 |
| Physical inactivity, n (%) | 288 | 64 (22.22) | 25 (26.3) | 39 (20.2) | 0.307 |
| Baseline PACC (z-score) | 288 | 0.04 ± 0.67 | 0.02 ± 0.66 | 0.05 ± 0.67 | 0.715 |
| CSF p-tau181 (pg/mL) | 274 | 16.36 ± 8.23 | 19.75 ± 11.23 | 14.60 ± 5.35 | <0.001 |
| CSF NfL (pg/mL) | 274 | 81.33 ± 28.78 | 87.50 ± 27.10 | 78.11 ± 29.18 | 0.008 |
| Global WMH volume (mm<sup>3</sup>) | 288 | 3294.03 ± 3791.62 | 3366.14 ± 3067.67 | 3258.53 ± 4108.36 | 0.803 |
| Global PVS volume (mm<sup>3</sup>) | 288 | 1596.70 ± 781.37 | 1711.29 ± 804.74 | 1540.30 ± 765.42 | 0.086 |

Note: Continuous variables are presented as mean ± SD and categorical variables as n (%). Group comparisons were performed using t-tests for continuous variables and χ^2^ tests for categorical variables. Aβ+ was defined as a CSF Aβ42/40 ratio < 0.071, and Aβ− as a ratio ≥ 0.071 [47].
Abbreviations: *APOE*, apolipoprotein E; Aβ, amyloid-beta; CSF, cerebrospinal fluid; FRS, Framingham Risk Score; NfL, neurofilament light chain; PACC, Preclinical Alzheimer’s Cognitive Composite; p-tau181, phosphorylated tau 181; PVS, perivascular spaces; SD, standard deviation; WMH, white matter hyperintensities.

At baseline, Aβ+ participants were older (t(358.59) = −3.45, p = 0.008), presented higher CSF NFL (t(389.31) = −4.635, p = 0.007) and CSF pTau181 levels (t(300.62) = −7.250, p < 0.001), and were more likely to be *APOE ε4* carriers (X² = 46.34(1), p < 0.001) than Aβ- participants (Table 1).

Over the follow-up period, the overall cognitive performance remained stable, as indicated by the main cognitive trajectory (time: β = 0.012 per year, SE = 0.017, t(290.974) = 0.688, p = 0.492). However, 36.6% of participants showed a negative slope, indicating a decline over time.

### 3.2 Associations between baseline CVRFs and cognitive decline

We examined the association between 10-year FRS at baseline and longitudinal PACC performance over an average follow-up of 6.57 years. Higher baseline FRS was significantly associated with a steeper decline in PACC over time (time × FRS: β = −0.018 per year, SE = 0.007, t(69.560) = −2.740, p = 0.006, Fig. 2B). A sensitivity analysis excluding the 27 participants with imputed FRS data yielded consistent results (time × FRS interaction: β = −0.022, SE = 0.006, *t*(250.823) = −3.390, *p* < .001). Furthermore, logistic regression analyses showed that missing FRS data were not significantly associated with age, sex, *APOE ε4* status, Aβ positivity, years of education, or PACC slope (all *p* > 0.180).

To elucidate the mechanisms underlying this association, we fitted six independent LME models, one for each baseline CVRFs, with FDR correction for multiple comparisons. Hypertensive participants at baseline showed a significantly steeper decline in PACC compared to non-hypertensive participants (time × hypertension: β= −0.050 per year, SE=0.012, t(287.598) = −3.853, pFDR < 0.001), with no significant associations observed for dyslipidemia, obesity, diabetes, physical inactivity, or smoking (all pFDR>0.518, Fig. 2C). When we performed sensitivity analyses with a combined LME model including both FRS and hypertension predictors, the association between FRS and longitudinal PACC performance was no longer statistically significant (time × FRS: β-0.008, SE = 0.007, t(28.610) = − 1.014, p = 0.311), but the one with hypertension remained unchanged, suggesting that the association between general cardiovascular risk (i.e. FRS) and cognitive decline may be largely driven by hypertension.

To further understand how hypertension behaves in our sample, we defined the risk profile of our hypertensive participants summarized in Supplementary Table S1. At baseline, hypertensive participants were older (t(256.93) = −4.985, p-value < 0.001) and had a higher prevalence of obesity (X²(1) = 7.378, p-value = 0.006) than non-hypertensive participants. For this reason, we implemented a sensitivity analysis controlling the LME model of hypertension for obesity. The results remained largely unchanged and statistically significant (time × hypertension: β=-0.049 per year, SE=0.013, t(288.1) = −3.777, p < 0.001).

### 3.3. Independent and synergistic effects of baseline hypertension and Aβ positivity on cognitive decline

Aβ positivity was significantly associated with longitudinal change in PACC performance, with Aβ+ participants exhibiting a steeper cognitive decline than Aβ- participants (time × Aβ positivity: β = −0.075 per year, SE = 0.013, *t*(296.545) = −5.607, *p* < 0.001).

Given the findings from our previous analyses, we focused subsequent analyses on hypertension to further investigate its association with cognitive decline. Hypertension was not significantly associated with Aβ positivity after adjustment for age, sex and APOE ε4 status (OR = 0.77, 95% CI 0.44–1.33, p = 0.350). A combined LME model including hypertension and Aβ positivity as predictors was fitted to assess their independent associations with cognitive decline. Both predictors showed significant independent associations with cognitive decline when included simultaneously in the model (Fig. 3A; time × hypertension: β = −0.050 per year, SE = 0.012, t(289.480) = −4.100, p < 0.001; time × Aβ positivity: β = −0.075 per year, SE = 0.013, t(297.386) = −5.786, p < 0.001).

**Figure 3.**
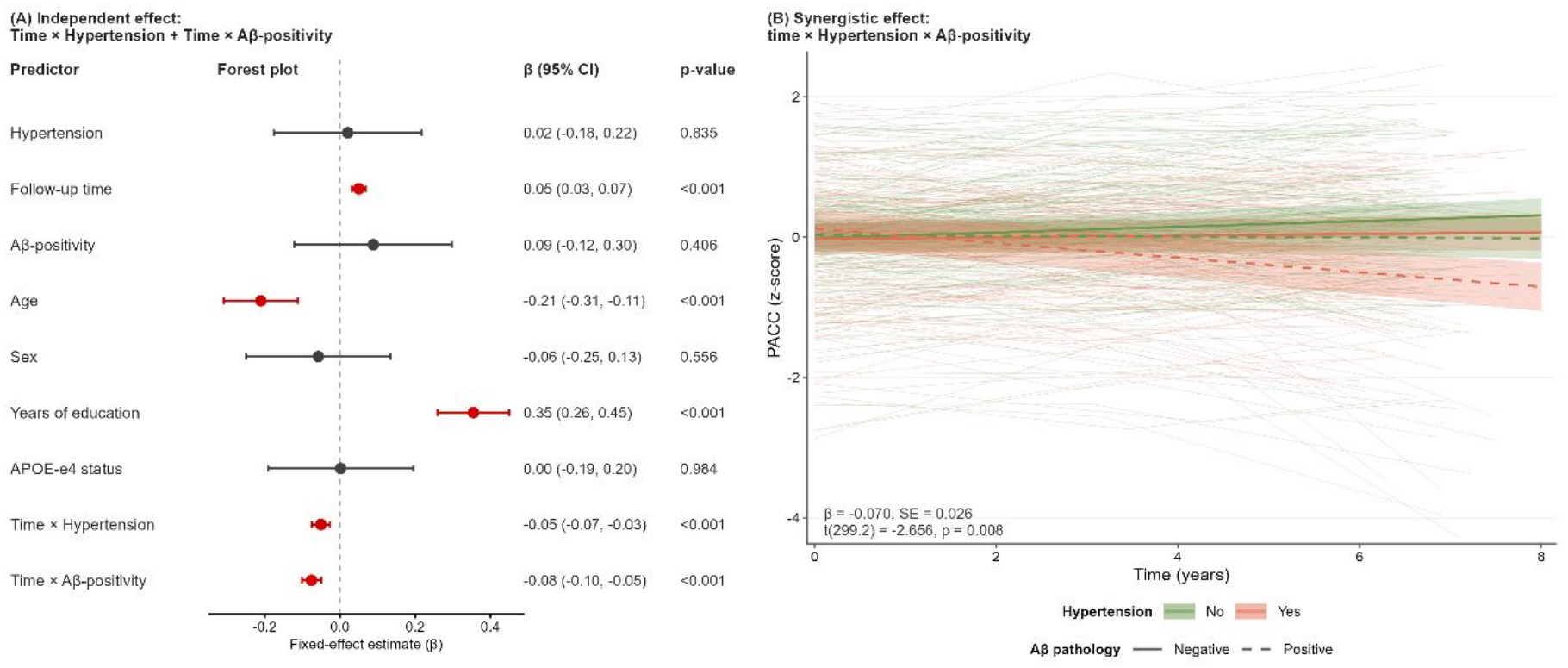
Hypertension and Aβ positivity independent and synergistic effects on cognitive decline. (A) Forest plot of the fixed effects from a combined LME model testing additive hypertension and Aβ positivity effects, adjusted for baseline age, sex, years of education and *APOE ε4* status. Time was modelled in years since baseline (unstandardized), so time-related coefficients represent annual change; continuous predictors were standardized. Significant time × hypertension and time × Aβ positivity interactions indicate that both factors were independently associated with cognitive change. Points show β estimates and horizontal bars show 95% confidence intervals. Red indicates p < 0.05. The dashed vertical line marks β = 0. (B) LME model predicting PACC testing the synergistic effect between hypertension and Aβ positivity: hypertensive participants (red) showed a steeper decline in PACC only among Aβ+ participants (dashed line), whereas non-hypertensive participants (green) showed a test–retest effect only among Aβ- participants (solid line). Shaded areas represent 95% CI. Thin lines show individual participant trajectories. Abbreviations: CVRFs, cardiovascular risk factor; PACC, preclinical alzheimer’s cognitive composite; SE, standard error; CI, confidence interval.

To study whether Aβ positivity moderated the association between baseline hypertension and longitudinal PACC performance, we fitted an LME model including a three-way interaction between time, baseline hypertension, and Aβ positivity. The three-way interaction was statistically significant (Fig. 3B; time × hypertension × Aβ positivity: β = −0.064 per year, SE = 0.026, t(299.20) = −2.656, p = 0.008), indicating that the association between baseline hypertension and longitudinal PACC change was significantly stronger in Aβ+ individuals. Stratified analyses showed that, on the one hand, among Aβ+ participants, non-hypertensive individuals showed no change in PACC over time (estimated slope = −0.005, SE = 0.016, p = 0.779), whereas hypertensive participants showed a significant decline (estimated slope = −0.097, SE = 0.019, p < 0.001). The difference in the estimated rates of cognitive change between the two groups was −0.092 (SE = 0.026, t(92.6) = −3.612, p < 0.001). On the other hand, among Aβ- participants, non-hypertensive individuals showed a significant increase in PACC over time, consistent with a test–retest (practice) effect (slope = 0.043, SE = 0.009, p < 0.001). This gain was attenuated in hypertensive participants, who showed no significant PACC change (slope = 0.013, SE = 0.010, p = 0.202). The difference in the estimated rates of cognitive change between the two groups was −0.030 (SE = 0.013, t(188) = −2.269, p = 0.024).

Finally, sensitivity analyses additionally adjusting for CSF p-tau181 and CSF NfL in a subsample (n = 274) yielded a similar three-way interaction effect, which remained statistically significant (time × hypertension × Aβ positivity: β = −0.064 per year, SE = 0.027, *t*(280.050) = −2.362, *p* = 0.018), indicating that the moderating effect of Aβ positivity was independent of other AD-related biomarkers (i.e. pTau) and a neurodegeneration biomarker (i.e. NfL) of non-specific processes involved in AD pathophysiology.

Secondary analyses on other cognitive composites are detailed in Supplementary Results. Baseline hypertension was associated with greater longitudinal decline in executive function and memory among the five cognitive domains assessed (attention, memory, visuospatial ability, language, and executive function), after correction for multiple comparisons (both pFDR < 0.05; Supplementary Fig. S1). Furthermore, only the association between baseline hypertension and longitudinal memory decline differed according to Aβ positivity (time × hypertension × Aβ positivity: β = −0.092 per year, p = 0.005; Supplementary Fig. S2), and remained significant after additional adjustment for obesity, CSF p-tau181, and CSF NfL.

### 3.4 cSVD markers as potential mediators

As an exploratory analysis, mediation analyses were performed to examine whether cSVD markers mediated the association between hypertension and PACC slope. We examined main associations between global and regional WMH and secondary associations with PVS volumes and the demographic and clinical variables in the study sample.

Global WMH volume was significantly positively associated with age (r = 0.255, 95% CI [0.144, 0.360], p < 0.001), whereas no significant differences were observed according to *APOE ε4* status, sex, or Aβ positivity. Similarly, global PVS volume showed a weak positive association with age (r = 0.116, 95% CI [0.000, 0.228], p = 0.050) and was significantly higher in females than in males (t(232.33) = 3.144, p = 0.002; mean = −2.967 vs. −3.043). No significant differences were observed according to *APOE ε4* status or Aβ positivity. A significant positive, modest-to-moderate association was observed between global WMH volume and PVS volume (r = 0.298, 95% CI [0.189–0.400,] p < 0.001).

All WMH and PVS models are shown in Fig. 4, and detailed statistics for each model, including non-significant associations, are reported in Supplementary Table S2. At baseline, hypertension was significantly associated with higher global WMH volumes (hypertension: β = 0.419, p < 0.001; Supplementary Fig. S3A), as well as higher WMH volumes in the ACA (hypertension: β = 0.499, pFDR < 0.001) and MCA territories (hypertension: β = 0.439, pFDR < 0.001) and in periventricular (hypertension: β = 0.445, pFDR < 0.001) and juxtacortical regions (β = 0.321, pFDR = 0.008) after multiple-comparison correction. Regarding longitudinal cognitive outcomes, higher global WMH volumes were associated with a steeper decline in PACC scores (WMH volumes: β = −0.041, p = 0.025; Supplementary Fig. S3B). At the regional level, only MCA WMH volume showed a nominally significant association with PACC decline (MCA WMH volume: β = −0.015, p = 0.022), which did not survive correction for multiple comparisons (pFDR = 0.094). In contrast, higher juxtacortical WMH volumes remained significantly associated with PACC decline after multiple-comparison correction (juxtacortical WMH volumes: β = −0.016, p = 0.015, pFDR = 0.029).

**Figure 4.**
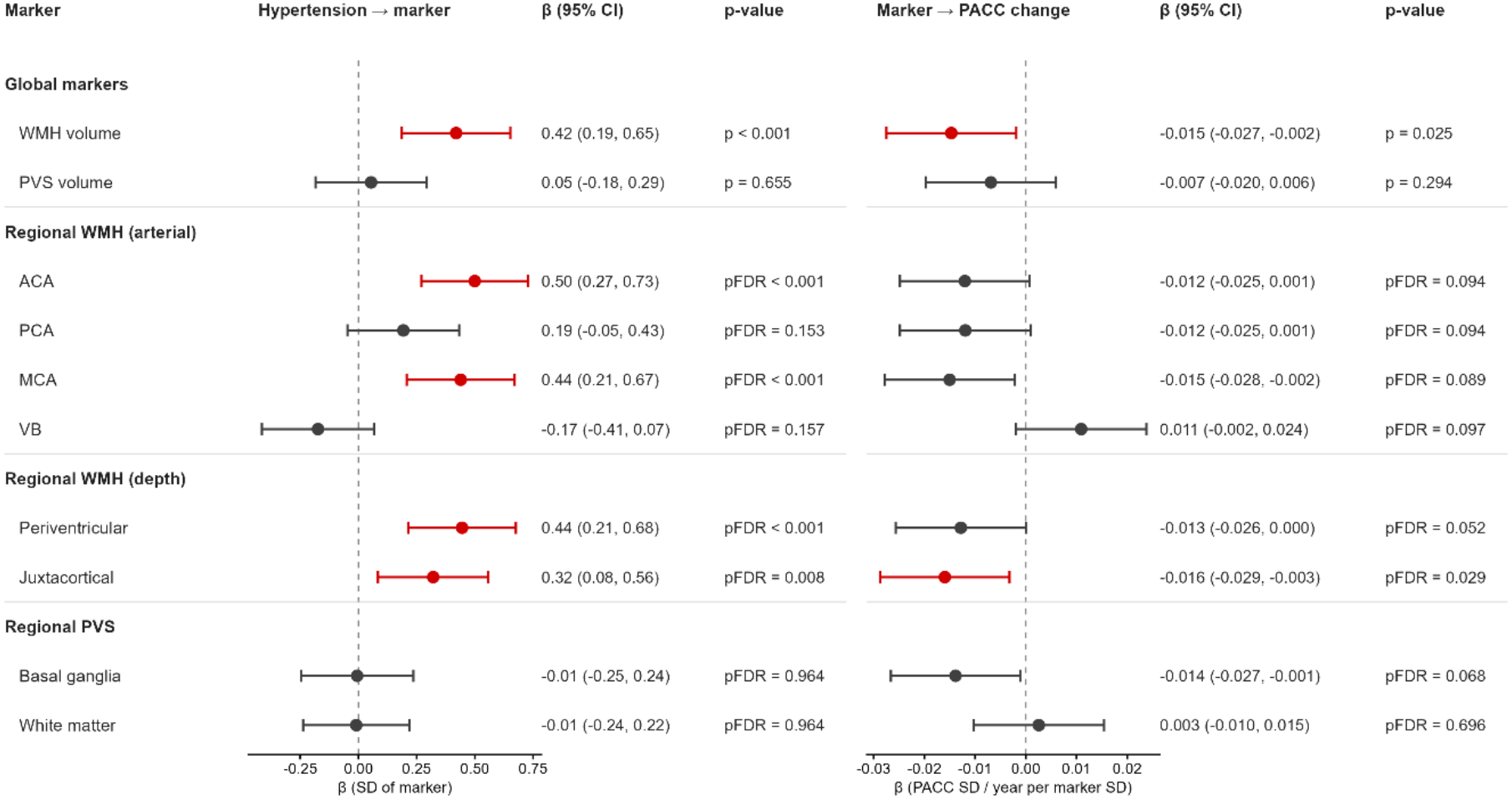
Association of baseline hypertension with cerebral small vessel disease (cSVD) markers, and of cSVD markers with longitudinal PACC change. Forest plot showing, for each marker, (left) the association between hypertension and the marker (linear independent models; β in SD of the z-scored marker) and (right) the association between the marker and PACC change over time (time × marker interaction in independent LME models; β in PACC SD per year per marker SD), with 95% CIs. Each row represents an independent model. All models were adjusted for baseline age, sex, years of education, and *APOE ε*4 status. Markers include global white matter hyperintensity (WMH) or perivascular space (PVS) volumes, and regional markers: WMH by arterial territory (ACA, PCA, MCA, VB) or depth (periventricular, juxtacortical), and PVS by region (basal ganglia, white matter). P-values are uncorrected for global markers and FDR-corrected (pFDR) for regional markers, within each family of regional markers. Red indicates pFDR < 0.05. Only global WMH volume and juxtacortical WMH were associated with both hypertension and PACC change. Abbreviations: ACA, anterior cerebral artery; CI, confidence interval; cSVD, cerebral small vessel disease; FDR, false discovery rate; LME, linear mixed-effects; MCA, middle cerebral artery; PACC, Preclinical Alzheimer Cognitive Composite; PCA, posterior cerebral artery; PVS, perivascular spaces; SD, standard deviation; VB, vertebrobasilar; WMH, white matter hyperintensities.

Neither global nor regional PVS volumes were significantly associated with hypertension at baseline. Regarding longitudinal cognitive outcomes, global PVS volume was not significantly associated with PACC decline, whereas basal ganglia PVS volume showed a nominal association (basal ganglia PVS volume: β = −0.013, p = 0.034) that became marginal after FDR correction (pFDR = 0.067).

#### 3.4.1 Mediation models: Global and juxtacortical WMH volumes as mediators

Given our associations with hypertension and cognitive decline (Fig. 4; Supplementary Fig. S3), global WMH volume was selected as the primary candidate for mediation analysis, with particular attention to juxtacortical WMH.

Neither global nor juxtacortical WMH significantly mediated the association between hypertension and PACC slope (global WMH: ACME = −0.023, 95% CI −0.092 to 0.031, p = 0.380; juxtacortical WMH: ACME = −0.027, 95% CI −0.095 to 0.006, p = 0.184). However, hypertension was significantly associated with a more negative cognitive trajectory through direct effects in both models (global WMH: ADE = −0.326, 95% CI −0.580 to −0.091, p = 0.004; juxtacortical WMH: ADE = −0.320, 95% CI −0.570 to −0.082, p = 0.005).

#### 3.4.2 Moderated mediation models: Aβ positivity as a moderator of the mediation model

To gain further insight into previous mediation analyses, we implemented moderated mediation models to test whether Aβ positivity could moderate the results.

For both global and juxtacortical WMH volumes, moderated mediation analyses indicated that the association between hypertension and cognitive decline differed according to Aβ positivity primarily through the direct effect, rather than through the indirect pathway mediated by WMH (Fig. 5). For global WMH, the difference in the ADE between Aβ- and Aβ+ participants was statistically significant (ΔADE = 0.579, 95% CI [0.026, 1.156], p = .037), whereas the difference in the ACME was not (ΔACME = −0.082, 95% CI [−0.200, 0.031], p = .136). Similarly, for juxtacortical WMH, the difference in the ADE was significant (ΔADE = 0.573, 95% CI [0.022, 1.154], p = .042), while the difference in the ACME did not reach statistical significance (ΔACME = −0.096, 95% CI [−0.237, 0.017], p = .096).

**Figure 5.**
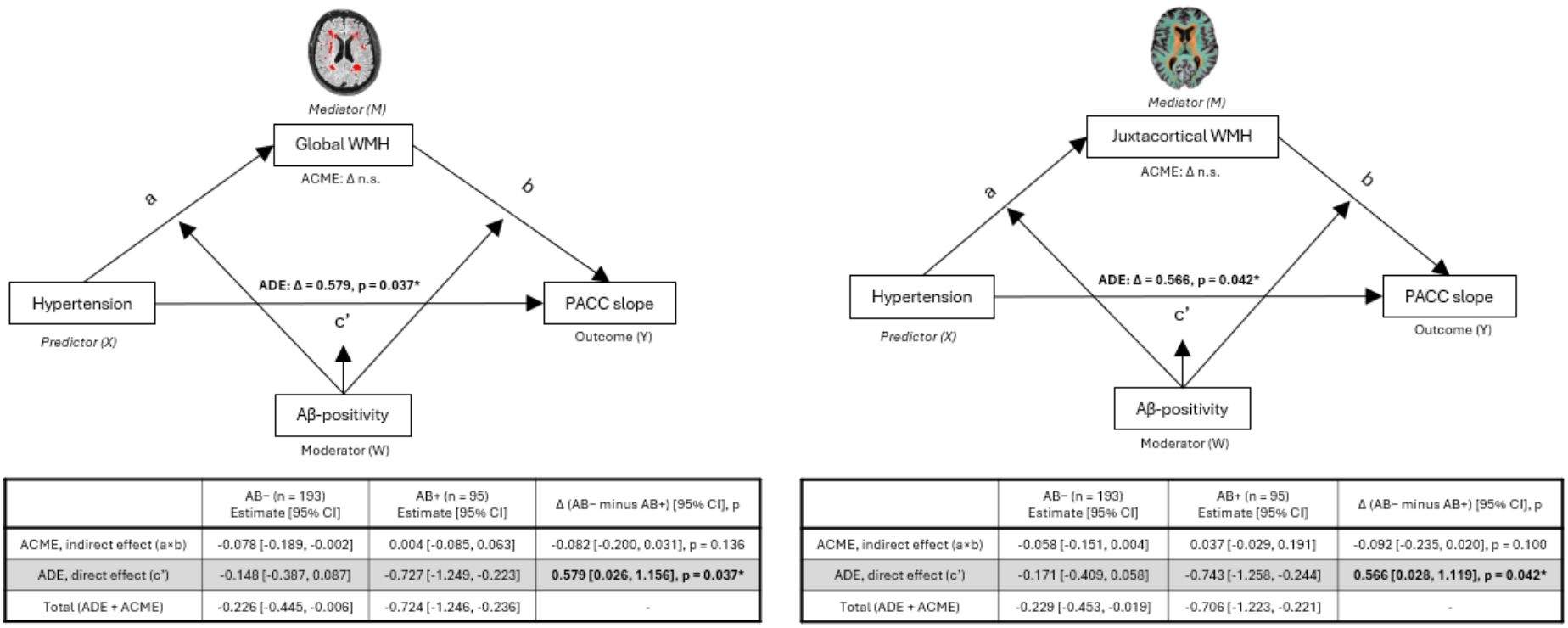
Moderated mediation analysis of hypertension, WMH volumes, and cognitive decline, by Aβ positivity. Conceptual model following Model 59 of Hayes: hypertension (X) predicts PACC slope (Y) directly (path c′) and indirectly through WMH volumes (M; paths a and b), with Aβ positivity (W) moderating all three paths. The table shows the indirect (ACME, a × b) and direct (ADE, c′) effects of hypertension in AB- and AB+, and their between-group difference (Δ = Aβ− minus Aβ+). In Aβ-, hypertension had a small indirect effect with no significant direct effect; in Aβ+, the indirect effect was negligible, and the direct effect was large and significant. Aβ status moderated the direct effect, not the WMH-mediated effect. Effects are in SD units of PACC slope, adjusted for age, sex, education and *APOE ε4*. Bold indicates a significant between-group difference (p < 0.05); 95% CI in brackets. Abbreviations: ACME, average causal mediation effect; ADE, average direct effect; Aβ, amyloid-β; Aβ-/Aβ+, amyloid-negative/positive; PACC, Preclinical Alzheimer Cognitive Composite; WMH, white matter hyperintensities.

## 4 Discussion

We investigated whether late-midlife cardiovascular risk was associated with cognitive decline in cognitively unimpaired individuals at increased risk of AD. Higher cardiovascular risk was associated with steeper cognitive decline, largely driven by hypertension. Hypertension and Aβ positivity were independently and synergistically associated with cognitive decline, suggesting an interplay between hypertension and early Aβ pathology in the preclinical stage of AD. In exploratory analyses of potential cerebrovascular pathways, although WMH burden was associated with both hypertension and cognitive decline, mediation analyses did not support WMH as a pathway linking hypertension to cognitive outcomes in our sample, regardless of Aβ positivity.

At baseline, 33% of the ALFA+ cohort were Aβ+. The mean 10-year FRS was 12%, indicating intermediate cardiovascular risk [39]. Dyslipidemia was highly prevalent (79%), potentially partly reflecting the genetic profile of the cohort: 54% carried at least one *APOE* ε4 allele, a higher proportion than reported in the general population [36]. As *APOE* is involved in cholesterol transport and the apoE4 isoform is associated with higher LDL-cholesterol levels, this enrichment may partly explain the high dyslipidemia prevalence [56].

In our cohort, higher midlife FRS was associated with steeper cognitive decline over the 6.5-year follow-up, consistent with previous studies reporting associations between cardiovascular risk and cognitive decline or dementia in cognitively unimpaired individuals from midlife to old age [11–13,21]. However, composite scores such as the FRS may mask the contribution of individual risk factors.

Among the individual CVRFs we examined, only hypertension was significantly associated with cognitive decline, in line with previous findings in midlife [11,57]. Furthermore, findings regarding hypertension and AD remain inconsistent in the literature, potentially reflecting differences in its definition, the populations studied, treatment status, the blood pressure components assessed, and the duration of exposure [58–60]. Most previous studies have defined hypertension using a single criterion (e.g. blood pressure cutoff) or a limited combination of criteria. By integrating diagnosis, treatment, and clinical alterations, our approach captures both cumulative disease burden and current physiological status, potentially improving risk classification. Diagnoses and treatment may reflect established pathology, whereas continuous measures (e.g., blood pressure and lipid levels) may underestimate risk in treated individuals [57]. The cognitive impact of systemic hypertension in individuals without overt cardiovascular disease may result from progressive subclinical vascular alterations, including arterial stiffening, increased pressure pulsatility, and atherosclerosis, which can promote arterial wall thickening and cerebral blood flow [14]. These findings support dementia prevention strategies focused on identifying high-risk individuals and prioritizing modifiable CVRFs such as hypertension. Randomized clinical trial evidence shows that blood pressure lowering modestly reduces the risk of dementia or cognitive impairment [61], including a reduction in mild cognitive impairment with intensive blood pressure control [62].

The six modifiable CVRFs examined were selected for their established relevance to dementia risk [15]. However, apart from hypertension, none was significantly associated with cognitive decline in our study, possibly because the low prevalence of some CVRFs limited statistical power. Additionally, the effects of certain cardiovascular risk factors on cognitive trajectories may depend on their duration and cumulative exposure [63], which may not be fully captured in the present study.

One of the principal findings of our study is an independent and synergistic effect of hypertension and preclinical Aβ positivity, with a steeper cognitive decline, particularly in memory, in hypertensive Aβ+ participants compared to their non-hypertensive counterparts who remained stable. This occurred despite no direct association between hypertension and Aβ. Notably, these effects emerged in a cognitively unimpaired sample that, at the sample level, did not show cognitive decline over the follow-up period. In addition, only non-hypertensive Aβ- participants showed positive practice effects in repeated cognitive testing [64], suggesting a favorable cognitive trajectory in the absence of both hypertension and Aβ pathology.

Our findings provide novel insights into late-midlife preclinical AD. In cognitively unimpaired old adults, Rabin et al. [22] reported both independent and interactive effects between global cardiovascular risk (i.e., FRS) and Aβ-PET burden on cognitive decline. In late midlife, Clark et al. [23] found a modest interaction of Aβ with hypertension or obesity on verbal memory decline, with no independent effects, despite few hypertensive participants. Indeed, our broader definition of hypertension may have improved sensitivity to both independent and interactive effects by identifying more individuals at risk.

The interaction between hypertension and Aβ positivity on cognitive decline observed in our study remained significant after adjustment for CSF p-tau181 and NfL. This suggests that it was not explained by these markers of downstream tau pathology and neurodegeneration but mainly driven by early AD pathology. In more advanced stages of the AD disease, vascular risk, mostly hypertension, has also been reported to interact with tau pathology and NfL on cognitive decline [65–67]. In particular, Da Ros et al. [68] found that hypertension interacted with CSF pTau181/Aβ42 status on cognitive decline, with no independent effects. In contrast, we defined Aβ status independently of p-tau181, allowing us to determine Aβ-related effects at an earlier point in the AD continuum. Conversely, some studies found no evidence of a synergistic effect between vascular risk and AD biomarkers on cognitive decline, suggesting rather an additive effect [20,21]. Investigating cohorts enriched with individuals at increased risk of AD, including those with preclinical AD may facilitate the identification of AD-related associations that could be less evident in more heterogeneous, community-based populations [26,69].

This synergistic effect may reflect the combined impact of hypertension-related vascular dysfunction and Aβ pathology. Hypertension-related endothelial dysfunction, blood–brain barrier disruption and impaired perivascular clearance may promote Aβ accumulation and neuroinflammation [70], while reduced cerebrovascular reserve and cSVD may further exacerbate neuronal dysfunction and cognitive decline [71]. In line with previous studies, we found that hypertension was associated with greater global WMH burden [24], which in turn was associated with steeper cognitive decline [72,73]. However, neither global nor juxtacortical WMH significantly mediated the association between hypertension and cognitive decline, whereas the direct effect of hypertension remained significant. Moderated mediation analyses supported the interaction between hypertension and Aβ positivity on cognitive decline and further showed that this moderation operates through the direct effect of hypertension, independently of WMH, rather than through the WMH-mediated indirect pathway. Together, these results suggest that the interplay between hypertension and Aβ pathology on cognitive decline may not be explained by WMH, or at least not in a large effect in this early AD population. This interpretation should be taken with caution, as the wide confidence intervals of the indirect effects do not rule out small mediated effects, particularly given the low WMH burden in our healthy sample. Importantly, our findings do not exclude that other cSVD-related brain injury may play a more prominent mediating role, or that the same WMH may play it at later disease stages, when vascular lesion burden is greater. Beyond structural cSVD markers such as WMH, alterations in cerebral perfusion may represent a relevant candidate mechanism through which hypertension could contribute to cognitive decline and potentially exacerbate the effects of Aβ pathology at this preclinical stage, alongside other early vascular alterations such as endothelial and blood–brain barrier dysfunction [70].

In exploratory regional analyses, only juxtacortical WMH were associated with both hypertension and cognitive decline, whereas WMH in the ACA and MCA territories were related to hypertension but not to cognitive decline. These findings should be interpreted cautiously, as differences in statistical significance across regions do not necessarily reflect differences in the strength of the associations. Moreover, the anatomical distribution of WMH does not necessarily reflect their underlying etiology, given their known heterogeneity and the possibility that different regional patterns may reflect distinct pathological processes, including vascular risk and AD pathology [31,32]. Neither global nor regional PVS showed significant associations with hypertension or cognitive decline, although these null findings should also be interpreted in light of the low PVS burden in our sample and the still uncertain clinical relevance of PVS volume measures [74].

Several limitations should be considered when interpreting the findings of this study. First, the relatively small sample size and potential selection bias should be acknowledged. However, the enrichment of the cohort with individuals at increased risk of AD, including a significant proportion of participants in the preclinical stage, represents an important strength, allowing us to investigate early AD-related changes. We also did not account for hypertension duration, despite evidence that cumulative exposure to hypertension may contribute to cerebrovascular damage and cognitive decline. Nor did we specifically investigate the influence of antihypertensive medication. Moreover, unaccounted vascular or lifestyle factors may have influenced mediation analyses. Given the observational design, causality cannot be inferred. Finally, we only considered baseline WMH and PVS burden and did not examine longitudinal changes across the three study visits. Other cSVD markers (e.g., lacunes, microbleeds, or siderosis) were not assessed, although the low WMH and PVS burden suggests that these more advanced features were probably rare.

In conclusion, our findings identify hypertension as a key modifiable risk factor associated with cognitive decline in cognitively unimpaired individuals, particularly in the presence of Aβ pathology, highlighting hypertension as a potential target for early dementia prevention. Further research is needed to elucidate the pathways underlying the interplay between vascular and Aβ pathology in the preclinical stage of AD.

## Data Availability

The data supporting the findings of this manuscript are not publicly available.

## Acknowledgements and Sources of Funding

This publication is part of the Barcelonaβeta Brain Research Center’s (BBRC) ALFA study. The authors would like to express their most sincere gratitude to the project participants, without whom this research would not have been possible. We thank all research and research support personnel involved in the recruitment, neuropsychological assessment, raw data processing, biological sample collection, storage and manipulation, among others that are part of the [ALFA Contributor List](https://www.barcelonabeta.org/en/alfa-study/contributorship).

This study received financial support from La Marató de tv3 (202318-30), under the project title “ATHERO: Interplay between subclinical atherosclerosis and Alzheimer’s disease in midlife”. The funders had no role in the design and conduct of the study, the collection, management, analysis, and interpretation of the data, the preparation, review, or approval of the manuscript, or the decision to submit the manuscript for publication.

The ALFA+ study receives funding from “la Caixa” Foundation (LCF/PR/GN17/50300004 and LCF/PR/SC22/68000001), the Pasqual Maragall Foundation and the Universities and Research Secretariat, Ministry of Business and Knowledge of the Catalan Government (grant no. 2021 SGR 00913), the Alzheimer’s Association, and an international anonymous charity foundation through the TriBEKa Imaging Platform project (TriBEKa-17-519007). The project that gave rise to these results received the support of a fellowship from the ‘la Caixa’ Foundation (ID 100010434). The fellowship code is LCF/BQ/PR26/12130005. Gemma Salvadó received funding from PI25/0035, funded by Instituto de Salud Carlos III (ISCIII) and cofunded by the European Union; from CIVP23S25644 by Fundación Ramón Areces; an Alzheimer’s Association Research Fellowship (AARF-22-972612), the Brightfocus Foundation (A2024007F), the Alzheimerfonden (AF-980942, AF22 994514, AF-1012218), Greta och Johan Kocks research grants and travel grants from the Strategic Research Area MultiPark (Multidisciplinary Research in Parkinson’s Disease) at Lund University, and from the ADDF at BBRC.

The authors thank Roche Diagnostics International for providing the kits for CSF biomarker measurements, which were central to this study. The authors also acknowledge F. Hoffmann-La Roche for sponsoring the amyloid PET study and GE HealthCare for providing the doses of ¹⁸F-flutemetamol PET. The NeuroToolKit is a panel of exploratory prototype assays designed to robustly evaluate biomarkers associated with key pathologic events characteristic of AD and other neurological disorders, used for research purposes only and not approved for clinical use (Roche Diagnostics International, Rotkreuz, Switzerland). Elecsys β-amyloid (1-42) CSF and Elecsys Phospho-Tau (181P) CSF assays are approved for clinical use. Elecsys is a trademark of Roche. All other product names and trademarks are the property of their respective owners.

This work was conducted within the framework of a collaborative project between the BBRC and the Centro Nacional de Investigaciones Cardiovasculares (CNIC). The authors gratefully acknowledge the CNIC for its institutional collaboration and support.

Juan Domingo Gispert was supported by the Spanish Ministry of Science and Innovation (RYC-2013-13054). He has also received research support from the EU/EFPIA Innovative Medicines Initiative Joint Undertaking AMYPAD (grant agreement 115952), EIT Digital (grant2021), and Ministerio de Ciencia y Universidades (grant agreement RTI2018-102261).

Gonzalo Sánchez-Benavides receives funding from the Ministerio de Ciencia e Innovación, Spanish Research Agency, PID2020-119556RA-I00; and the grant CP23/00039, funded by the Instituto de Salud Carlos III(ISCIII) and co-funded by the European Union/FSE+.

Oriol Grau-Rivera receives funding from the Alzheimer’s Association Research Fellow-ship Program (2019-AARF-644568), from Instituto de Salud Carlos III(PI19/00117); the Spanish Ministry of Science, Innovation and Universities (Juan de la Cierva programme IJC2020-043417-I); and the grantIJC2020-043417-I, funded by MCIN/AEI/10.13039/501100011033and the European Union NextGenerationEU/PRTR.

## Consent

The ALFA study was conducted in accordance with the directives of the Spanish Law 14/2007, of July 3, on Biomedical Research (Ley 14/2007de Investigación Biomédica). The ALFA study protocol was approved by the Independent Ethics Committee Parc de Salut Mar, Barcelona, and registered at ClinicalTrials.gov (Identifier: NCT01835717). All participants accepted the study procedures by signing the study’s informed consent form, which had also been approved by the same Institutional Review Board.

