## Supplementary Material for "Interplay Between Late-Midlife Cardiovascular Risk and amyloid-β positivity on Cognitive Decline in Cognitively Unimpaired Individuals at Increased Risk for Alzheimer’s Disease"

[#] **Co-last author**

***Corresponding author:**

Gemma Salvadó, PhD

BarcelonaBeta Brain Research Center (BBRC)

Wellington, 30, 08005, Barcelona, Spain

Email: gsalvado@barcelonabeta.org

### Supplementary Methods

Secondary cognitive domain analyses examined longitudinal changes in five cognitive domains: attention, episodic memory, executive function, language, and visuospatial ability. Domain-specific composite scores were derived from neuropsychological tests administered at baseline and the two follow-up visits. The attention composite included the Digit Span subtest of the Wechsler Adult Intelligence Scale–Fourth Edition (WAIS-IV), the Symbol Span subtest of the Wechsler Memory Scale–Fourth Edition (WMS-IV), and the Trail Making Test Part A (TMT-A).The episodic memory composite included measures from the Spanish versions of the Free and Cued Selective Reminding Test (FCSRT; total free and total immediate recall, and total free and total delayed recall), the Memory Binding Test (MBT; total free and paired recall, both immediate and delayed), and the Logical Memory (LM) subtest of the WMS-IV (immediate recall, delayed recall, and recognition of Stories B and C).The executive function composite included the Trail Making Test Part B (TMT-B), the WAIS-IV Coding and Matrix Reasoning subtests, the NIH Toolbox Flanker Inhibitory Control and Attention Test, and the inhibition and flexibility indices of the Five-Digit Test (FDT). Language was assessed with the Semantic Fluency Test (number of animals named in 1 min). The visuospatial composite included the WAIS-IV Visual Puzzles subtest and the Judgment of Line Orientation subtest of the Repeatable Battery for the Assessment of Neuropsychological Status (RBANS). Each raw score was standardized into a z-score using the mean and standard deviation of a baseline CSF biomarker–negative group (A-T-[N]-, $n = 248$) as reference. For domains comprising multiple tests, composite scores were calculated by averaging the corresponding standardized scores. Tests for which higher raw scores indicated poorer performance (TMT-A, TMT-B, and the Five-Digit Test indices) were reverse-coded before standardization, so that higher z-scores consistently indicated better cognitive performance. Longitudinal associations between baseline cardiovascular risk factors and changes in each cognitive domain, and moderation of amyloid-beta (Aβ)-positivity putative associations, were examined using linear mixed-effects models, as described in the main Methods.

### Supplementary Results

To assess whether hypertension was associated with specific cognitive change over time considering several domains, we fitted independent linear mixed-effect (LME) models for each of the five cognitive domains, including the time × hypertension interaction (Supplementary Fig. S1). After correction for multiple comparisons across the five domains (Benjamini–Hochberg FDR), hypertension was associated with a steeper decline in executive function ($\beta = -0.028$, $SE = 0.011$, $t(265.9) = -2.43$, $pFDR = 0.040$) and memory ($\beta = -0.044$, $SE = 0.016$, $t(269.4) = -2.86$, $pFDR = 0.023$). For language, a trend in the same direction was observed but did not reach statistical significance after correction ($\beta = -0.030$, $SE = 0.015$, $t(268.5) = -1.96$, $p = 0.051$, $pFDR = 0.084$). No differences in trajectories were detected for visuospatial function ($\beta = -0.013$, $SE = 0.016$, $pFDR = 0.405$) or attention ($\beta = -0.014$, $SE = 0.014$, $pFDR = 0.405$).

We then explored whether the effect of hypertension on cognitive decline varied according to the presence of Aβ-positivity, in the domains showing a significant time interaction (executive function and memory). To this end, we included the time × hypertension × Aβ-positivity three-way interaction in the models (Supplementary Fig. S2). For memory, this interaction was significant ($\beta = -0.106$, $SE = 0.032$, $t(278.8) = -3.33$, $p < 0.001$), indicating that the hypertension-related decline was more pronounced in Aβ-positive participants. Visually, participants with hypertension and Aβ+ showed a decline in memory, whereas trajectories in the remaining groups remained relatively stable. In contrast, no significant three-way interaction was observed for executive function ($\beta = -0.036$, SE = 0.024, $t(276.9) = -1.49$, $p = 0.139$).

### Supplementary Tables

**Table S1** Baseline demographic differences between hypertensive and non-hypertensive participants.

| Variables | Hypertensive<br>(N = 122) | Non-hypertensive<br>(N = 166) | p-value |
| --- | --- | --- | --- |
| Age | 62.3 ± 4.47 | 59.6 ± 4.35 | $p<0.001$ |
| Years of education | 13.5 ± 3.42 | 13.7 ± 3.63 | 0.687 |
| Sex | 71 (58.2%) females | 100 (60.2%) females | 0.819 |
| APOE-ε4 carriers | 64 (52.46%) | 91 (54.82%) | 0.782 |
| Diabetes | 8 (6.56%) | 8 (4.82%) | 0.707 |
| Dyslipidemia | 96 (78.69%) | 132 (79.52%) | 0.980 |
| Smoking | 14 (11.48%) | 24 (14.46%) | 0.574 |
| Obesity | 63 (51.64%) | 58 (34.94%) | 0.006 |
| Inactivity | 29 (23.77%) | 35 (21.08%) | 0.690 |
| PACC at baseline | -0.01 ± 0.64 | 0.07 ± 0.69 | 0.293 |
| Aβ positivity | 40 (32.79%) | 55 (33.13%) | 1.000 |
| CSF pTau181 | 16.6 ± 8.76 | 16.2 ± 7.84 | 0.673 |
| CSF NFL | 82.5 ± 26.3 | 80.5 ± 30.6 | 0.557 |
| Global WMH volumes | 4423.63 ± 5267.74 | 2463.82 ± 1737.80 | $<0.001$ |
| Global PVS volumes | 1656.44 ± 835.57 | 1552.80 ± 738.50 | 0.275 |

Note: T-test for continuous variables and chi-Square Test ($X^2$) for categorical variables.

Abbreviations: SD, standard deviation; SE, standard error; APOE, apolipoprotein E; FRS, framingham risk score; CSF, cerebrospinal fluid; Aβ, beta-amyloid; PACC, preclinical alzheimer’s cognitive composite; PVS, perivascular spaces.

**Table S2** Results of LM and LME models examining global and regional WMH and PVS main associations

| Model | Outcome | Predictor | β (CI 95%) | SE | *t(df)* | *p* | *pFDR* |
| --- | --- | --- | --- | --- | --- | --- | --- |
| **A. LM. Outcome = WMH regional; predictor = hipertensió** | | | | | | | |
| A1 | WMH Global | Hypertension | 0.419 (0.186, 0.652) | 0.118 | 3.542 | < 0.001 | - |
| A2 | WMH ACA | Hypertension | 0.499 (0.270, 0.728) | 0.116 | 4.292 | < 0.001 | < 0.001 |
| A3 | WMH MCA | Hypertension | 0.439 (0.207, 0.671) | 0.118 | 3.728 | < 0.001 | < 0.001 |
| A4 | WMH PCA | Hypertension | 0.193 (-0.047, 0.432) | 0.122 | 1.582 | 0.115 | 0.153 |
| A5 | WMH VB | Hypertension | -0.174 (-0.415, 0.068) | 0.123 | -1.418 | 0.157 | 0.157 |
| A6 | WMH PV | Hypertension | 0.445 (0.214, 0.676) | 0.117 | 3.788 | < 0.001 | < 0.001 |
| A7 | WMH JXC | Hypertension | 0.321 (0.084, 0.558) | 0.120 | 2.664 | 0.008 | 0.008 |
| **B. LME. Outcome = Δ PACC; predictor = WMH regional × Time** | | | | | | | |
| B1 | Δ PACC | WMH Global × Time | -0.014 (-0.027, -0.001) | 0.006 | -2.247 (286.710) | 0.025 | - |
| B2 | Δ PACC | WMH ACA × Time | -0.012 (-0.025, 0.001) | 0.007 | -1.841 (281.888) | 0.067 | 0.094 |
| B3 | Δ PACC | WMH MCA × Time | -0.015 (-0.028, -0.002) | 0.007 | -2.297 (287.564) | 0.022 | 0.094 |
| B4 | Δ PACC | WMH PCA × Time | -0.012 (-0.025, -0.025) | 0.007 | -1.814 (292.025) | 0.071 | 0.089 |
| B5 | Δ PACC | WMH VB × Time | 0.011 (-0.002, 0.024) | 0.007 | 1.665 (288.771) | 0.097 | 0.097 |
| B6 | Δ PACC | WMH PV × Time | -0.013 (-0.026, 0.000) | 0.007 | -1.954 (288.432) | 0.052 | 0.052 |
| B7 | Δ PACC | WMH JXC × Time | -0.016 (-0.029, -0.003) | 0.007 | -2.454 (283.557) | 0.015 | 0.029 |
| **C. LM. Outcome = PVS regional; predictor = hipertensió** | | | | | | | |
| C1 | PVS Global | Hypertension | 0.054 (-0.184, 0.292) | 0.121 | 0.447 | 0.655 | - |
| C2 | PVS BG | Hypertension | -0.005 (-0.247, 0.235) | 0.122 | -0.046 | 0.963 | 0.963 |
| C3 | PVS WM | Hypertension | -0.009 (-0.237, 0.218) | 0.115 | -0.083 | 0.934 | 0.963 |
| **D. LME. Outcome = Δ PACC; predictor = PVS regional × Time** | | | | | | | |
| D1 | Δ PACC | PVS Global × Time | -0.006 (-0.026, -0.001) | 0.006 | -1.051 (283.202) | 0.294 | - |
| D2 | Δ PACC | PVS BG × Time | -0.013 (-0.169, 0.007) | 0.006 | -2.131 (283.186) | 0.034 | 0.067 |
| D3 | Δ PACC | PVS WM × Time | 0.002 (-0.010, 0.015) | 0.006 | 0.392 (285.543) | 0.696 | 0.695 |

Note: Linear regression models (LM) were used for cross-sectional analyses, whereas linear mixed-effects models (LMM) were used for longitudinal analyses. Abbreviations: β, regression coefficients; SE, standard errors; df, degrees of freedom; CI, confidence intervals; FDR, false discovery rate; WMH, white matter hyperintensities; PVS, perivascular spaces; ACA, anterior cerebral artery; MCA, middle cerebral artery; PCA, posterior cerebral artery; VB, vertebrobasilar territory;

PACC, preclinical Alzheimer cognitive composite; BG, basal ganglia; WM, white matter.

### Supplementary Figures

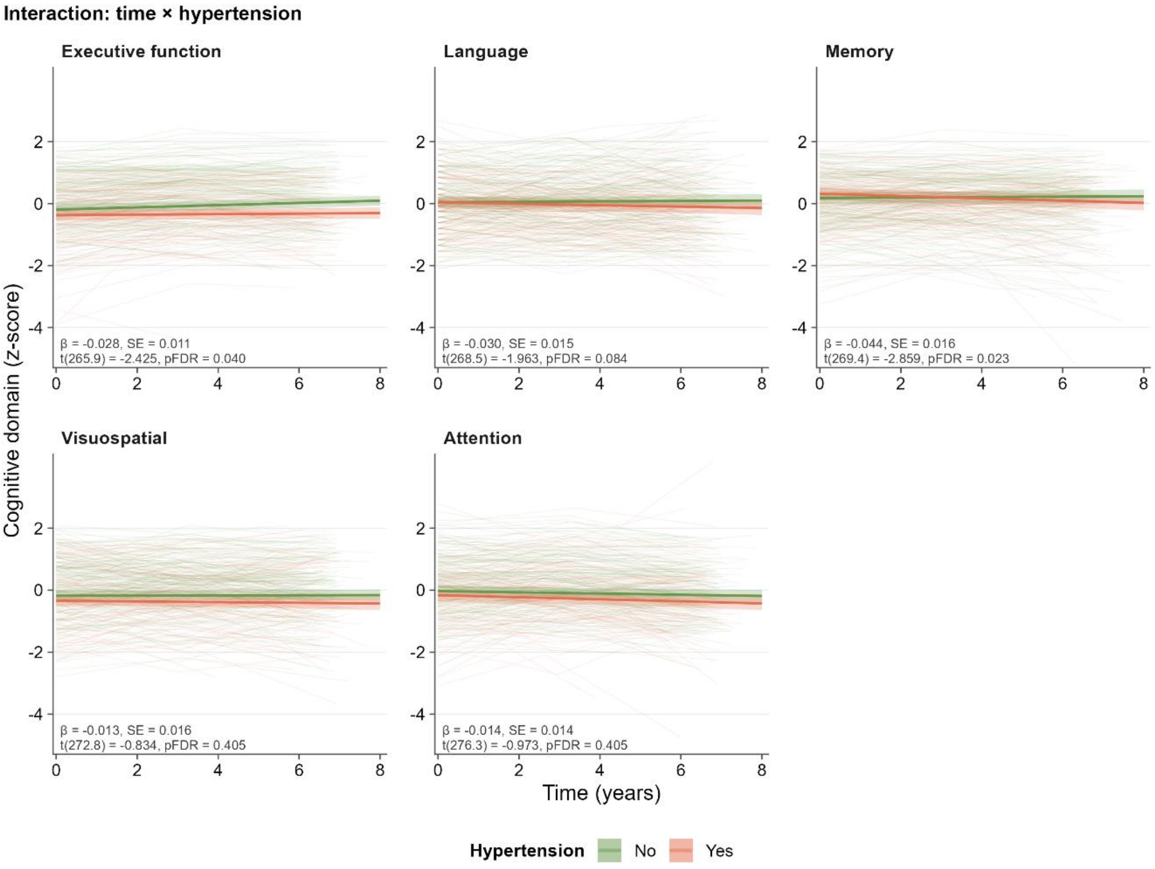



**Figure S1** Spaghetti plots with separate panels for each cognitive domain (executive function, language, memory, visuospatial function, and attention). Thick lines represent the mean trajectories estimated by LME models in non-hypertensive participants (green) and hypertensive (red), with shaded bands indicating 95% confidence intervals. Thin background lines represent individual observed trajectories. Participants with hypertension showed a steeper decline in executive function (pFDR = 0.040) and memory (pFDR = 0.023) compared with participants without hypertension. No significant interactions were observed for language (pFDR = 0.084), visuospatial function (pFDR = 0.405), or attention (pFDR = 0.405).

Abbreviations: FDR, false discovery rate; LME, linear mixed-effects model; pFDR, FDR-corrected p-value (Benjamini–Hochberg method); SE, standard error.

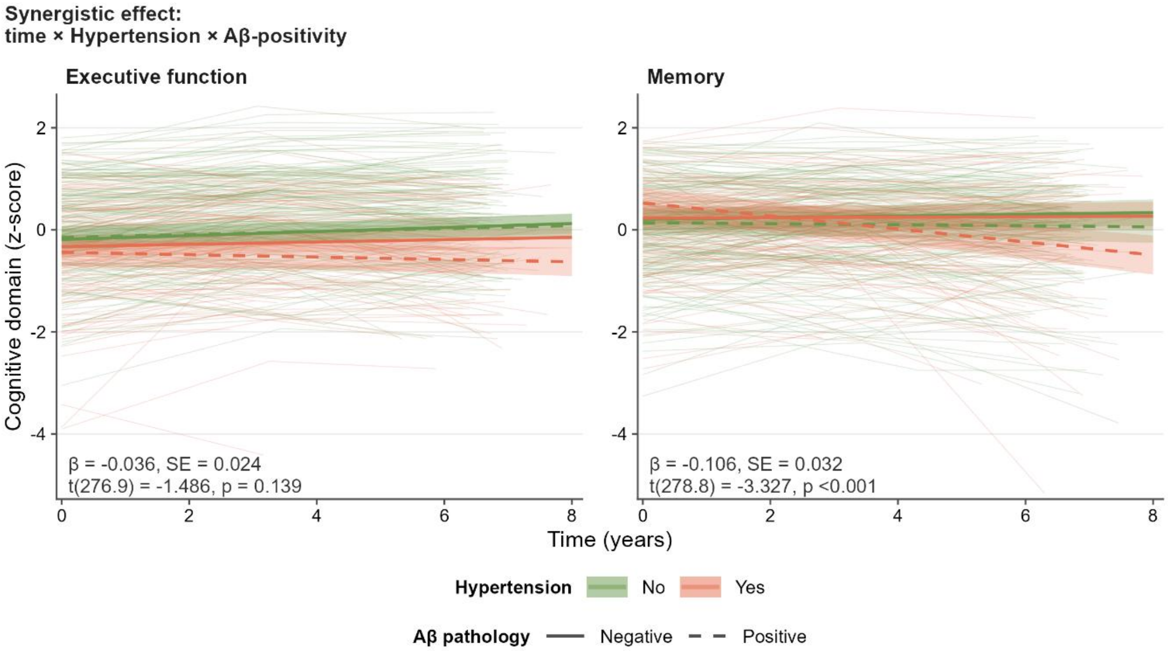



**Figure S2** Spaghetti plots with two panels (executive function and memory). Lines represent the mean trajectories estimated by LMMs according to hypertension status (green, no hypertension; red, hypertension) and Aβ pathology (solid line, negative; dashed line, positive), with shaded bands indicating 95% confidence intervals. Thin background lines represent individual observed trajectories. This interaction was significant for memory ($p < 0.001$), where participants with hypertension and Aβ positivity showed the steepest decline, but not for executive function ($p = 0.139$).

Abbreviations: Aβ, amyloid-beta; LMM, linear mixed-effects model; SE, standard error.

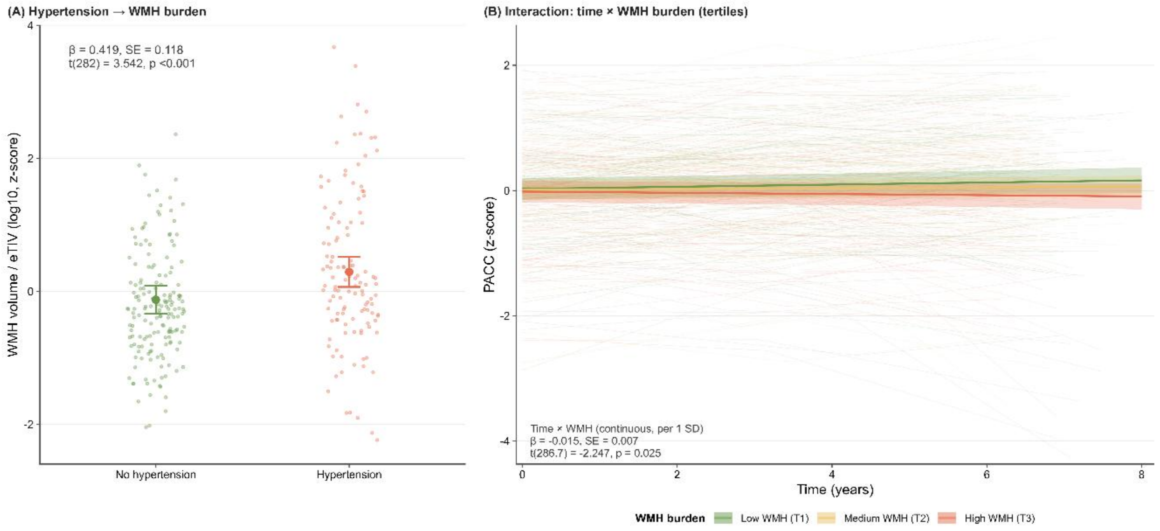


**Figures S3** (A) Jittered scatter plot showing individual data points showing white matter hyperintensity (WMH) volume, normalized by estimated total intracranial volume (eTIV), log10-transformed and z-scored (y-axis), in participants without hypertension (green) and with hypertension (red). Dots with error bars represent the group estimates with 95% confidence intervals. Participants with hypertension showed higher WMH burden than those without hypertension. (B) Spaghetti plot showing the estimated trajectories of PACC over follow-up time estimated by LME, stratified by WMH burden tertiles (low, T1, green; medium, T2, yellow; high, T3, red). Shaded bands indicate 95% confidence intervals and thin background lines represent individual observed trajectories. Participants with high WMH burden showed more pronounced declining PACC trajectory (red tertile). The time × WMH interaction, modeled with WMH as a continuous variable, was significant.

Abbreviations: eTIV, estimated total intracranial volume; LME, linear mixed-effects model; PACC, preclinical Alzheimer cognitive composite; SE, standard error; WMH, white matter hyperintensities.
